# Early economic modelling of metagenomics for severe presentations of infectious respiratory disease to inform future trial design

**DOI:** 10.64898/2026.12.16.26370616

**Authors:** Padraig Dixon

**Author notes:** Corresponding author. Padraig Dixon, Nuffield Department of Primary Care Health Sciences, University of Oxford, Radcliffe Primary Care Building, Radcliffe Observatory Quarter, Woodstock Road, Oxford OX2 6GG, United Kingdom.

## Abstract

**Background:** Respiratory metagenomics (RMg) offers rapid, comprehensive pathogen identification in hospitalised patients with severe respiratory infection, but prospective comparative evidence of clinical benefit remains limited. Before large-scale randomised controlled trials (RCTs), early economic modelling can identify parameter uncertainties influencing diagnostic outcomes and priorities for future evidence generation.

**Methods:** We developed a decision tree model comparing RMg with polymerase chain reaction (PCR) testing in a hypothetical cohort of 10,000 hospitalised patients with suspected severe respiratory infection. Disease prevalence, diagnostic sensitivity and specificity, and downstream antimicrobial prescribing outcomes were parameterised using published clinical evaluations. Because RMg accuracy estimates depend on the standard used to adjudicate detections, diagnostic parameters were specified under three scenarios: culture alone; culture with confirmatory testing of discordant detections; and an RMg service using predefined thresholds for reporting microbial organisms. Uncertainty analyses included sensitivity analysis of diagnostic outcomes using regression models, estimation of reductions in outcome standard deviations under parameter certainty, break-even analysis, and a PCR reclassification sensitivity analysis.

**Results:** RMg and PCR yielded similar true-positive rates across scenarios, but modelled false-positive rates differed. Against culture alone, mean RMg false positives were 1,139 per 10,000 patients (95% simulation interval 595–1,828), compared with 2,014 (1,563–2,507) for PCR using sample-level accuracy estimates. RMg false positives were 348 (85–793) after confirmatory testing of culture-discordant detections and 165 (12–504) under the embedded service parameterisation, compared with 1,734 (1,310–2,196) and 1,964 (1,503– 2,468) for PCR, respectively. RMg specificity was the main driver of uncertainty in RMg false positives (R²=0.90, 0.96 and 0.98 across scenarios), whereas PCR false-positive uncertainty reflected both prevalence and PCR specificity. An illustrative PCR reclassification analysis narrowed the mean false-positive difference in every scenario and reversed it under the culture-only scenario at both assumed reclassification fractions; the 95% simulation interval included no difference at the lower fraction (8/11). Prevalence primarily drove true-positive uncertainty for both strategies.

**Conclusions:** The model produced broadly comparable true-positive yields for RMg and PCR. In the main analysis, which used culture-only PCR accuracy, RMg generated fewer modelled false positives across all three RMg scenarios. However, an assumption-based analysis that reclassified some PCR-positive, culture-negative results substantially narrowed this difference. The comparison is therefore sensitive to the reference standard and adjudication assumptions. Future studies should prioritise consistent sample-level adjudication of discordant results in both arms, and measurement of downstream clinical consequences. The ability of RMg to identify unexpected organisms also warrants evaluation.

## INTRODUCTION

Identification of the causative organisms in patients hospitalised with severe respiratory infections is a critical step in identifying appropriate antimicrobial therapy and patient care more generally (1–4). Traditional diagnostic methods, such as sputum and blood culture, can have limited sensitivity and may yield results slowly, leading to potentially inappropriate therapy (5). Modern technologies such as polymerase chain reaction (PCR) can identify multiple pathogens and support earlier clinical decisions than culture, but target only a predefined list of target organisms, and do not provide genomic information on antimicrobial resistance (6).

Metagenomic sequencing offers the potential for faster and more accurate pathogen identification (6–10). Metagenomics, in this context, refers to the sequencing and analysis of all nucleic acids in a particular clinical sample without the need for prior culturing of the sample or for amplification (11). Respiratory metagenomics (RMg) can detect nearly all microbial species in clinical samples, including novel or unexpected organisms, and can provide information on virulence and antimicrobial resistance (12). However, the associated workflows require specialised expertise, analysis depends on evolving reference databases, distinguishing infection from colonisation remains challenging (11, 13), and reliance on other microbiological and clinical data for interpretation can be necessary (7, 14).

Prospective studies have assessed the feasibility and clinical impact of implementing metagenomics, including for severe presentations of respiratory disease (10, 15, 16). Some of these studies have demonstrated workflows that suggest pathogens and antimicrobial resistance markers can be rapidly identified from lower respiratory tract samples (7).

However, despite this promise, robust evidence of RMg clinical benefit in terms of patient outcomes and cost remains limited (17). Conducting large-scale randomised controlled trials (RCTs) in this context is challenging because of the complex, urgent, and variable nature of severe respiratory infections. Both RCTs and any subsequent implementation would require significant investment in equipment, personnel, data management, and the integration of sequencing workflows into existing clinical and laboratory infrastructures.

In this paper, we therefore used early economic modelling to evaluate the potential value of implementing RMg in clinical practice as a step to informing the design of future trials of this technology. A decision tree model (18) was used to help identify which elements of the model most strongly influence outcomes and therefore where additional data from subsequent trials would likely be most informative.

## METHODS

We developed a decision tree model to compare two diagnostic strategies, metagenomic sequencing and PCR, in a hypothetical cohort of hospitalised patients with suspected severe respiratory infection. Each simulated patient had an underlying infection status, and underwent diagnostic testing with either RMg or PCR.

The decision tree (Figure 1) represents the initial choice of diagnostic test and the resulting test outcomes (positive [T⁺] or negative [T⁻]). Combining test results with underlying disease status (disease positive [D⁺] or negative [D⁻]) yields four diagnostic outcomes: true positive (TP), false negative (FN), false positive (FP), and true negative (TN). Estimates and assumptions on disease prevalence and test-specific sensitivity and specificity were used to estimate expected diagnostic accuracy for each strategy.

**Figure 1:**
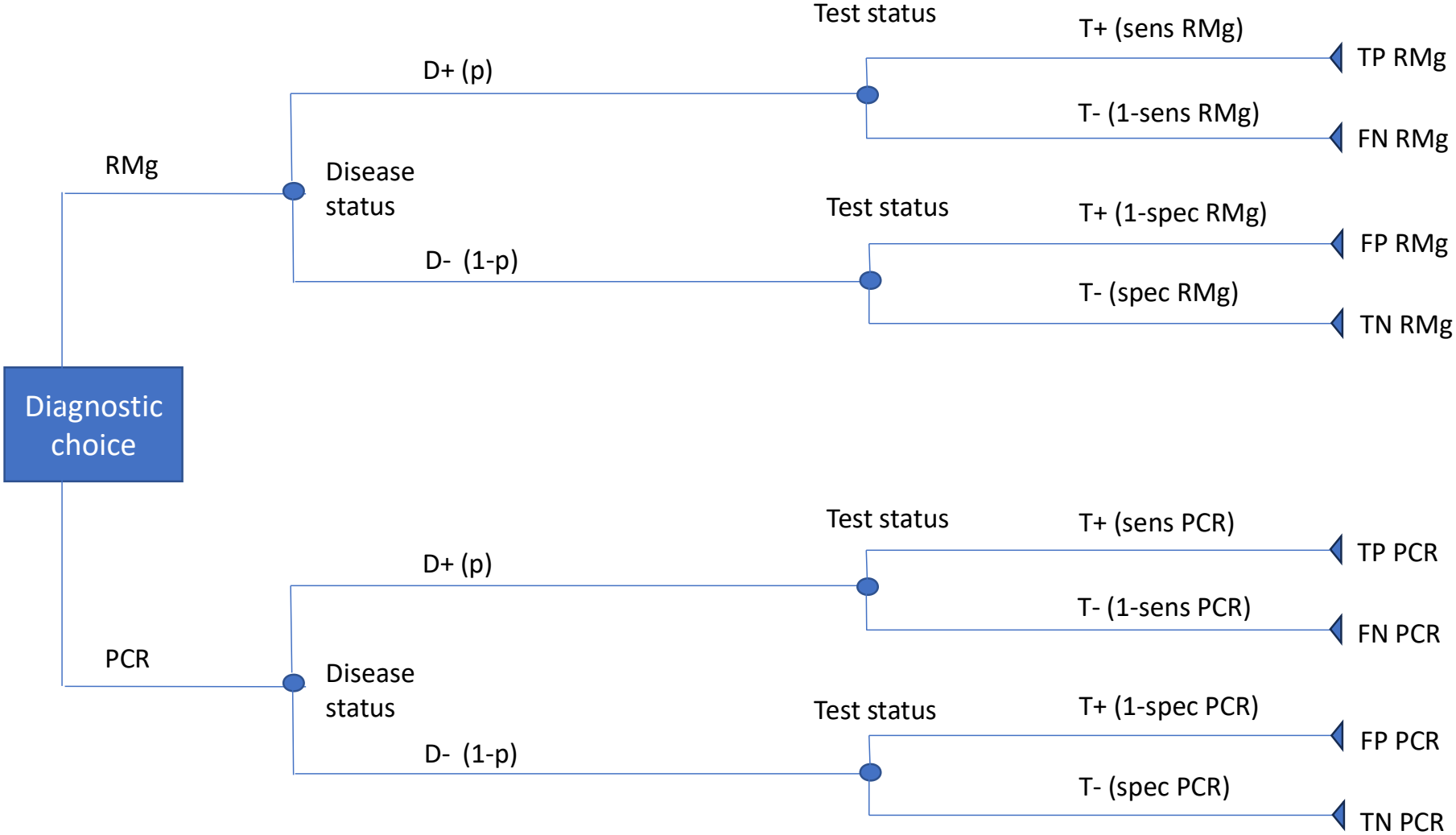
Decision tree. Note to Figure 1: The square node is a decision point representing a mutually exclusive choice. Circular nodes represent random events associated with a probability to quantify the uncertainty. Triangular nodes represent the final or terminal stage of a particular branch in the tree. RMg: Respiratory metagenomics. PCR: Polymerase chain reaction. D+/D- Disease positive/disease negative. p: Disease prevalence. T+/T- Test positive/Test negative. Sens: Sensitivity. Spec: Specificity. TP: True positive. TN: True negative. FP: False positive. FN: False negative.

Downstream clinical outcomes were modelled separately from diagnostic accuracy to reflect how diagnostic test results are used in routine clinical practice. Antimicrobial prescribing decisions were not assumed to depend directly on the underlying diagnostic correctness (i.e. true positive or false negative status), which was modelled as being unobservable to clinicians at the point of decision-making. Instead, these probabilities were derived or measured directly from published evaluations of RMg and PCR in the context of severe respiratory infection. In the absence of data on patient-level outcomes such as survival, values for these downstream outcomes were treated as distinct outcomes.

### Reference standard scenarios

Estimates of RMg specificity depend on the standard against which detections are assessed. Culture may be an imperfect comparator for fastidious or non-culturable organisms, or samples influenced by prior antimicrobial exposure. We therefore ran the model under three different parameterisations of RMg diagnostic accuracy.

The first (Scenario 1) used RMg accuracy assessed against a “culture only” standard. The second (Scenario 2) modelled RMg accuracy assuming further testing of culture-discordant detections. The third (Scenario 3) used accuracy assessed against abundance thresholds validated for clinical interpretation, with discrepant results investigated further. PCR accuracy parameters were held constant across the three scenarios. Prevalence, which was assumed to be the same for each technology, differed between scenarios: in Scenario 2 the culture-discordant detections confirmed by further testing were counted as infections, and in Scenario 3 prevalence was modelled using data from Alcolea-Medina et al (16). PCR outcomes therefore also differ across scenarios.

Different clinical evaluations were used to identify and extract the data required to parameterise the decision tree. The first scenario used data from the culture-based results reported by Charalampous et al. The second calculated diagnostic counts after confirmatory investigation of culture-discordant RMg detections also using data from Charalampous et al. The third used the reported performance of a metagenomics service employing predefined microbial abundance thresholds in Alcolea-Medina (16) et al. PCR diagnostic accuracy was obtained from Rodríguez-Gómez et al (19). Poole et al.(20) was used to obtain downstream PCR-associated antimicrobial prescribing outcomes. RMg antimicrobial prescribing outcomes, being mutually exclusive in model, were represented by a Dirichlet distribution. PCR prescribing outcomes, which may overlap in the model, were represented by separate beta distributions.

### Uncertainty analysis

We attempted to quantify the extent to which uncertainty in individual parameters or groups of parameters contributed to overall variability in outcomes. We used techniques drawn from value of information analysis (21) but modified to reflect the specific modelling context of this work. In particular, given the absence of cost data and quality-adjusted life-year estimates, we focused on outcomes generated by the decision tree to assess which aspects of diagnostic performance or clinical behaviour would be most informative to measure in a future trial.

We used Monte Carlo simulation to explore how uncertainty in model inputs translated into uncertainty in model outputs. Outcomes were generated by simulating patient counts using multinomial models for diagnostic outcomes (true/false positives/negatives) and RMg antimicrobial prescribing categories, and binomial models for PCR antimicrobial outcomes. The analysis used 10,000 probabilistic iterations, each simulating a cohort of 10,000 patients. Outcomes were reported as counts per 10,000 simulated patients. For single-parameter sensitivity analysis, we used the conditional expected diagnostic counts for each parameter draw.

### Identifying drivers of outcome uncertainty

Following Jalal et al (22), we used single-parameter linear regression analysis between each input (e.g. specificity) and the conditional expected outcome (e.g. expected false-positive counts). The importance of each parameter was measured as the proportion of outcome variability explained by these regression models, expressed as an R^2^ value:

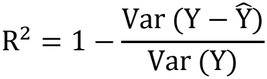

where Y is the measured outcome from simulations and Ŷ is the value predicted from the regression. Larger R^2^ values were interpreted as indicating a greater share of the parameter variability in the outcome. This calculation was undertaken on a parameter-by-parameter basis.

### Quantifying potential reductions in uncertainty

We estimated how much uncertainty in each outcome could be reduced if a particular parameter were known with certainty. For each outcome–parameter pair, we calculated the change in the standard deviation of the outcome suggested by conditioning on each parameter (23):

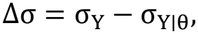

Where σ_Y_, σ_Y|θ_ are, respectively, the overall standard deviation of the conditional expected outcome (across parameter draws) and the standard deviation remaining after accounting for that parameter’s association with the outcome. This can be interpreted as the estimated reduction in parameter-related outcome uncertainty that would result from more precise knowledge of that parameter.

### Threshold analysis

We assessed the break-even values at which RMg and PCR would yield equal true-positive or false-positive counts. With prevalence shared between strategies, the true-positive difference is Np(Sens_RMg − Sens_PCR), and the false-positive difference is N(1−p)(Spec_PCR − Spec_RMg). Thus, for 0<p<1, prevalence changes the magnitude but cannot switch the direction of the comparison. Break-even values are therefore the corresponding PCR sensitivity and specificity values. We summarised the sampled PCR thresholds and the probability that RMg sensitivity or specificity exceeded the corresponding PCR parameter. We compared the algebraic break-even values with the central 95% ranges of the relevant RMg parameter distributions and reported the probability that RMg had higher sensitivity or specificity than PCR.

### PCR reclassification sensitivity analysis

To explore sensitivity to differential sample adjudication, we modelled different reclassification assumptions using data from the Rodríguez-Gómez et al (19) study. A fraction f of the 99 discordant PCR detections was moved from the culture-negative to the reference-positive group, and PCR sensitivity and specificity were recalculated. We also examined f = 8/11 (=0.727), the confirmation fraction observed for culture-discordant RMg detections in Charalampous et al. (15), and f = 0.858, the proportion of Rodríguez-Gómez et al (19) apparent false-positive detections occurring in patients with prior antibiotic treatment targeting the detected organism. The scenario-specific target-population prevalence was held fixed at the value used in the corresponding RMg scenario.

## DATA

### Parameterising the decision tree

Model parameters for the RMg arm of the decision tree were sourced from Charalampous et al (15). In that study, the reference standard for RMg sensitivity and specificity was culture, with culture-positive samples for clinically relevant pathogens considered true positives. Discordant results between RMg and culture were further investigated using 16S rRNA sequencing or pathogen-specific quantitative PCR. Charalampous et al report RMg specificity of 81% (95% CI 68%–90%) against culture only, increasing to 94% (95% CI 83%–99%) once confirmatory results were taken into account. These data informed the first and second parameterisation scenarios respectively. Charalampous et al report that 3 of the 11 culture-discordant RMg detections in culture-negative samples were not confirmed by further testing. In Scenario 2 the 8 confirmed detections were therefore reclassified as true positives, giving an RMg specificity of 46 of 49 (94%), together with a prevalence of 50 of 99 and an RMg sensitivity of 47 of 50.

The third parameterisation scenario uses the performance data reported by Alcolea-Medina et al (16) for lower respiratory tract samples. Alcolea-Medina et al undertook a single-centre prospective evaluation of a rapid respiratory metagenomic service for intensive care patients. Results were interpreted in the context of validated abundance thresholds used to identify reportable detections. They found an RMg sensitivity for bacteria of 97% (95% CI 87%–100%) and specificity 98% (89%–100%).

PCR diagnostic accuracy parameters were based on Rodríguez-Gómez et al (19). Against culture, Rodríguez-Gómez et al reported sample-level sensitivity of 57/61 (93.4%) and specificity of 184/283 (65.0%). Poole et al (20) was used as the source for PCR-associated antimicrobial prescribing outcomes, including escalation, de-escalation and results-directed therapy.

For diagnostic accuracy parameters with published numerators and denominators, beta distributions were parameterised using a Jeffreys prior (24). PCR sensitivity and specificity were represented by Beta(57.5, 4.5) and Beta(184.5, 99.5), respectively, based on the Rodríguez-Gómez et al (19) sample-level counts. RMg antimicrobial prescribing outcomes were modelled as mutually exclusive categories using a Dirichlet distribution, with concentration parameters set to observed counts plus 0.5 (24). Poole et al reported the denominators for the PCR prescribing outcomes used here: escalation in 9/100 patients, de-escalation in 42/100, and results-directed therapy in 80/100. These were represented by Beta(9, 91), Beta(42, 58), and Beta(80, 20), respectively. Sensitivity and specificity were sampled independently from each other.

### Data

Table 1 summarises parameters used in the decision tree model.

**Table 1.** Base-case model parameters.

| **Parameter description** | **Distribution** | **Parameters** | **Source** | **Notes** |
|---|---|---|---|---|
| Prevalence | Beta | α=42.5, β=57.5 | Charalampous et al | Observed prevalence from the RMg performance dataset; applied equally to both model arms. |
| RMg sensitivity | Beta | α=39.5, β=3.5 | Charalampous et al | Calculated against respiratory culture (Scenario 1); see Table 1a for Scenarios 2 and 3. |
| RMg specificity | Beta | α=46.5, β=11.5 | Charalampous et al | Specificity defined using culture-negative samples; reflects culture-based reference standard. |
| PCR sensitivity | Beta (Jeffreys) | α=57.5, β=4.5 | Rodríguez-Gómez et al (19) | Sample-level sensitivity 57/61 (93.4%); Jeffreys posterior distribution. |
| PCR specificity | Beta (Jeffreys) | α=184.5, β=99.5 | Rodríguez-Gómez et al (19) | Sample-level specificity 184/283 (65.0%); Jeffreys posterior distribution. |
| RMg antimicrobial escalation | Dirichlet component | Counts + 0.5 | Charalampous et al | Part of mutually exclusive antimicrobial outcome categories; Jeffreys prior applied. |
| RMg antimicrobial de-escalation | Dirichlet component | Counts + 0.5 | Charalampous et al | Modelled jointly with other RMg antimicrobial outcomes via Dirichlet–multinomial sampling. |
| RMg prevent escalation | Dirichlet component | Counts + 0.5 | Charalampous et al | Represents prevention of unnecessary escalation or reassurance; mutually exclusive category. |
| RMg no impact | Dirichlet component | Counts + 0.5 | Charalampous et al | Explicit “no change” category reported in RMg study; not available for PCR. |
| PCR antimicrobial escalation | Beta (n=100) | α=9, β=91 | Poole et al | Poole reported 9/100 for escalation; Beta(9, 91) preserves the observed proportion and denominator-based concentration. |
| PCR antimicrobial de-escalation | Beta (n=100) | α=42, β=58 | Poole et al | Poole reported 42/100 for de-escalation; Beta(42, 58) preserves the observed proportion and denominator-based concentration. |
| PCR results-directed therapy | Beta (n=100) | α=80, β=20 | Poole et al | Poole reported 80/100 for results-directed therapy; Beta(80, 20) preserves the observed proportion and denominator-based concentration. |

Parameters that differ between the three modelled scenarios are described in Table 1a. All other model parameters were included as per Table 1.

**Table 1a.** RMg parameters by reference standard and reporting scenario.

| **Parameter** | **Scenario 1: culture standard** | **Scenario 2: adjudicated** | **Scenario 3: embedded service** |
|---|---|---|---|
| Prevalence | Beta(42.5, 57.5)<br>42 of 99 samples | Beta(50.5, 49.5)<br>50 of 99 samples | Beta(39.5, 50.5)<br>39 of 89 samples |
| RMg sensitivity | Beta(39.5, 3.5)<br>39 of 42 | Beta(47.5, 3.5)<br>47 of 50 | Beta(38.5, 1.5)<br>38 of 39 |
| RMg specificity | Beta(46.5, 11.5)<br>46 of 57 | Beta(46.5, 3.5)<br>46 of 49 | Beta(49.5, 1.5)<br>49 of 50 |
| Source | RMg: Charalampous et al; PCR: Rodríguez-Gómez et al (19) | RMg: Charalampous et al; PCR: Rodríguez-Gómez et al (19) | RMg: Alcolea-Medina et al; PCR: Rodríguez-Gómez et al (19) |

Note to Table 1a: beta distributions were parameterised with Jeffreys priors (α = x + 0.5, β = n − x + 0.5). PCR diagnostic accuracy parameters were held constant across scenarios at sensitivity Beta(57.5, 4.5) and specificity Beta(184.5, 99.5), based on sample-level counts from Rodríguez-Gómez et al (19) (57/61 and 184/283). Poole et al (20) informed PCR antimicrobial prescribing outcomes only.

### Data and code availability

Data and code used in this paper are available from github.com/pdixon-econ/RMg.

## RESULTS

### Decision tree analysis

Against a culture reference standard, RMg yielded an expected 3,939 true positives and 303 false negatives per 10,000 patients, compared with 3,964 true positives and 278 false negatives for PCR. RMg generated 1,111 false positives compared with 2,014 for PCR, with 4,646 and 3,743 true negatives, respectively. Under Scenarios 2 and 3, the expected RMg false-positive counts were 303 and 112 per 10,000, compared with 1,731 and 1,965 for PCR at the prevalence of each scenario.

In the culture-reference scenario, probabilistic sensitivity analysis produced similar true-positive yields for RMg and PCR (mean 3,906 and 3,941 per 10,000, respectively), with overlapping simulation intervals (Table 2). RMg generated fewer false positives, with a mean of 1,139 per 10,000 (95% simulation interval 595–1,828), compared with 2,014 for PCR (1,563–2,507). True-negative counts were correspondingly higher for RMg (mean 4,608; 95% interval 3,645–5,599) than for PCR (3,735; 3,042–4,442).

**Table 2.**
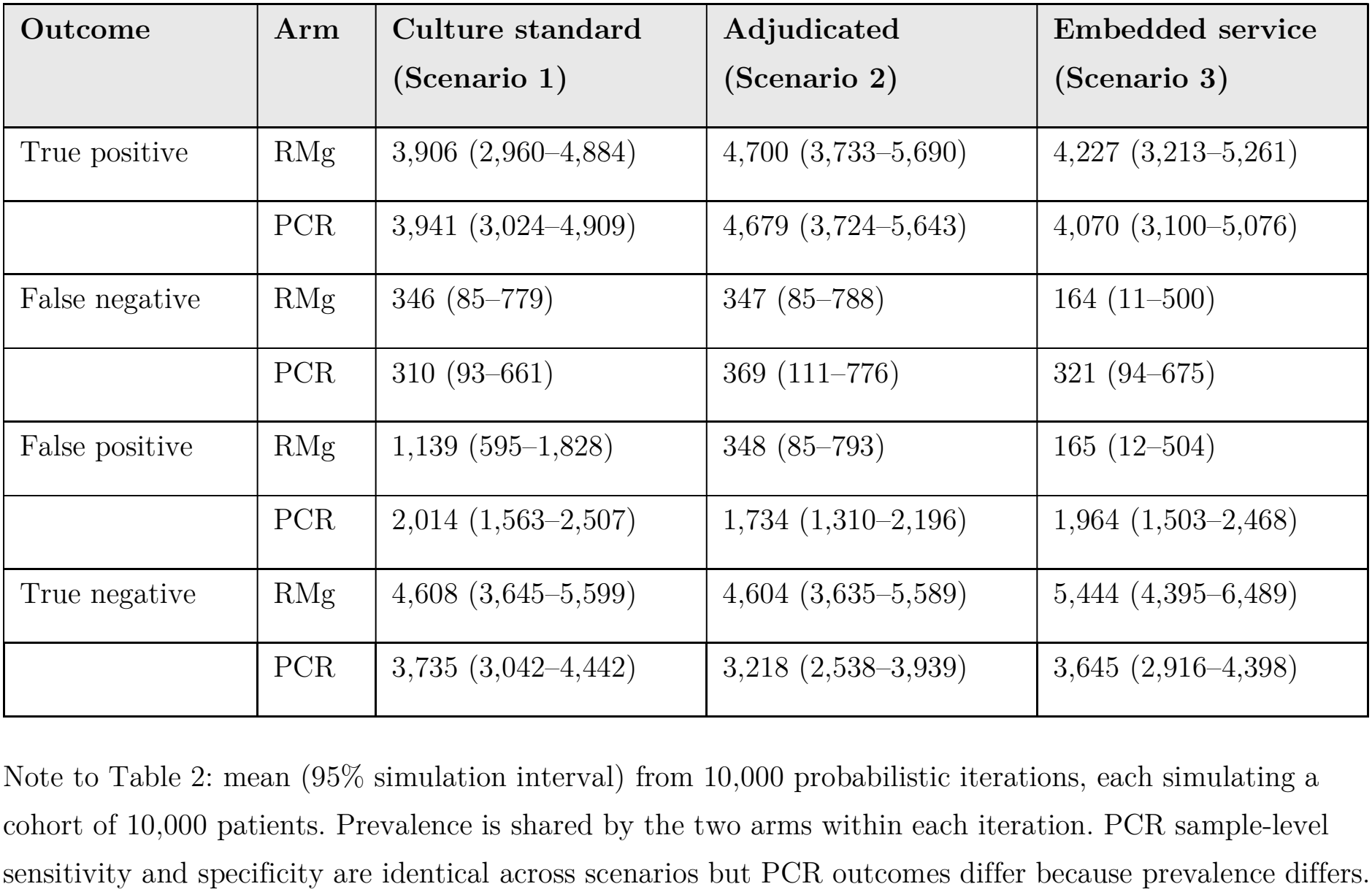
Diagnostic accuracy outcomes per 10,000 patients for RMg and PCR under each RMg reference standard scenario: probabilistic sensitivity analysis.

Against culture alone, RMg generated a mean of 874 fewer false positives per 10,000 than PCR. After modelled confirmatory testing of culture-discordant RMg detections, this difference increased to 1,386 fewer false positives; under Scenario 3, RMg generated 1,799 fewer false positives than PCR. RMg and PCR true-positive yields remained similar in Scenarios 1 and 2 (3,906 versus 3,941; 4,700 versus 4,679), while RMg generated 157 more true positives than PCR under Scenario 3 (4,227 versus 4,070), although the simulation interval for this difference included zero (Table 7). These comparisons are conditional on the external sample-level PCR accuracy evidence and are not head-to-head estimates.

Scenario 2 should be interpreted as an RMg-specific adjudication scenario rather than a fully symmetric comparison, because equivalent additional investigation was not applied to PCR-discordant results.

The modelled downstream impact of diagnostic testing on antimicrobial prescribing differed in both magnitude and structure between strategies (Table 3).

**Table 3.** Antimicrobial prescribing outcomes per 10,000 patients: probabilistic sensitivity analysis.

| **Outcome** | **Mean** | **2.5<sup>th</sup>** | **97.5<sup>th</sup>** |
|---|---|---|---|
| *RMg (categories modelled as mutually exclusive given source data)* |  |  |  |
| Escalation | 2,188 | 1,457 | 2,984 |
| De-escalation | 2,633 | 1,866 | 3,490 |
| Prevent escalation | 3,170 | 2,338 | 4,084 |
| No impact | 2,009 | 1,311 | 2,808 |
| *PCR (categories modelled as overlapping, not mutually exclusive, given source data)* |  |  |  |
| Escalation | 902 | 419 | 1,551 |
| De-escalation | 4,206 | 3,262 | 5,195 |
| Results-directed therapy | 8,006 | 7,169 | 8,737 |

Note: mean (95% simulation interval) from 10,000 probabilistic iterations, each simulating a cohort of 10,000 patients.

Across the PSA, RMg testing was associated with antimicrobial escalation in a mean of 2,188 per 10,000 patients (95% interval 1,457–2,984), de-escalation in 2,633 (1,866–3,490), prevention of escalation in 3,170 (2,338–4,084), and no modelled impact in 2,009 (1,311– 2,808). Per 10,000 patients, PCR testing was associated with antimicrobial escalation in 902 (95% interval 419–1,551), de-escalation in 4,206 (3,262–5,195), and results-directed intervention in 8,006 (7,169–8,737).

### Uncertainty analysis

We regressed each conditional expected diagnostic outcome on individual parameters using linear regression (Table 4).

**Table 4.** Proportion of diagnostic outcome variance explained by each parameter alone for Scenario 1 (culture used as reference).

| **Outcome** | **Arm** | **Parameter** | **R<sup>2</sup>** |
|---|---|---|---|
| **True positive** | RMg | Prevalence | 0.868 |
|  |  | RMg sensitivity | 0.126 |
|  | PCR | Prevalence | 0.913 |
|  |  | PCR sensitivity | 0.089 |
| **False positive** | RMg | RMg specificity | 0.899 |
|  |  | Prevalence | 0.099 |
|  | PCR | Prevalence | 0.539 |
|  |  | PCR specificity | 0.472 |

Note: R<sup>2</sup> from single-parameter linear regression models. Parameters explaining less than 1% of variation are not reported.

For true-positive outcomes, prevalence was the main driver of variation in expected counts, explaining 86.8% of RMg and 91.3% of PCR variation; sensitivity explained 12.6% and 8.9%, respectively. For RMg false positives, specificity explained 89.9% of variation and prevalence 9.9%. For PCR false positives, prevalence explained 53.9% and PCR specificity 47.2%. RMg specificity remained the largest individual driver of RMg false-positive variation under Scenarios 2 and 3 (R²=0.955 and 0.978).

### Potential reductions in uncertainty

We also estimated how the standard deviation of conditional expected outcomes would be reduced if individual parameters were known with certainty (Table 5).

**Table 5.** Estimated reduction in standard deviation of conditional expected false-positive counts if parameter known exactly for Scenario 1.

| **Outcome** | **Parameter** | **% variance** | **SD reduction (per 10,000)** |
|---|---|---|---|
| RMg False Positives | RMg specificity | 89.9% | 216.1 |
| RMg False Positives | Prevalence | 9.9% | 16.0 |
| PCR False Positives | Prevalence | 53.9% | 76.5 |
| PCR False Positives | PCR specificity | 47.2% | 65.3 |

Note: Sensitivity was similar between RMg and PCR; this table presents false-positive standard-deviation reductions for Scenario 1. Estimates are based on conditional expected counts.

For RMg false positives, fixing RMg specificity was associated with an estimated reduction in standard deviation of 216.1 cases per 10,000, while fixing prevalence would reduce it by 16.0. For PCR false positives, fixing PCR specificity was associated with a reduction of 65.3 per 10,000 and fixing prevalence with a reduction of 76.5. The standard deviation of expected RMg false positives was 317 per 10,000 under Scenario 1, 185 under Scenario 2 and 133 under Scenario 3; the corresponding reductions associated with fixing RMg specificity were 216, 146 and 114 per 10,000.

### Threshold analysis

We assessed algebraic break-even values for the differences in true-positive and false-positive counts between RMg and PCR (Table 6). Because prevalence is shared between strategies, there is no prevalence threshold that changes which strategy has the higher count.

**Table 6.** Threshold analysis. Ranges are the central 95% of sampled values under Scenario 1; the corresponding ranges under Scenarios 2 and 3 are given in the text.

| **Outcome** | **Parameter** | **Threshold** | **Culture-standard 95% range** | **Within culture-standard 95% range** | **Interpretation** |
|---|---|---|---|---|---|
| False positive | RMg specificity | 0.650 (PCR specificity mean) | 0.69–0.89 | No | RMg FP lower across the RMg central 95% specificity range. |
| False positive | Prevalence | No interior threshold | 0.33–0.52 | — | Shared prevalence changes magnitude but cannot reverse the FP difference. |
| True positive | RMg sensitivity | 0.927 (PCR sensitivity mean) | 0.82–0.98 | Yes | RMg TP higher when sensitivity >0.927; P(RMg sensitivity > PCR)=45.1%. |

For false positives, the break-even value is RMg specificity equal to PCR specificity. The mean sampled PCR specificity was 0.650 (central 95% range 0.594–0.704), below the Scenario 1 RMg specificity central 95% range of 0.691–0.894. Thus, RMg generated fewer false positives throughout this RMg specificity range under the revised parameterisation. The probability that RMg specificity exceeded PCR specificity was 99.1% in Scenario 1 and 100% in Scenarios 2 and 3.

For true positives, the break-even value is RMg sensitivity equal to PCR sensitivity. The mean sampled PCR sensitivity was 0.927 (central 95% range 0.851–0.977). The probability that RMg sensitivity exceeded PCR sensitivity was 45.1%, 54.6% and 81.6% in Scenarios 1, 2 and 3, respectively.

### PCR reclassification sensitivity analysis

The main comparison uses PCR accuracy measured against culture alone, whereas the RMg scenarios include alternative adjudication or reporting-threshold assumptions. We therefore examined how the comparison changed when a fraction of PCR-positive, culture-negative samples was assumed to be reclassified. The scenario-specific target prevalence was held fixed.

Under both non-zero reclassification assumptions, the mean RMg-minus-PCR false-positive difference narrowed in all three scenarios (Table 7). This pattern follows from where the reclassified PCR specificity values fall relative to mean RMg specificity, which was 0.802, 0.930 and 0.971 under Scenarios 1, 2 and 3 respectively: reclassified PCR specificity (0.870 and 0.927) exceeds the culture-only RMg value but remains below the adjudicated and embedded-service values. At f = 8/11, the culture-only mean difference reversed to 394 additional RMg false positives per 10,000, but its 95% simulation interval included no difference. At f = 0.858, the mean difference was 720 additional RMg false positives and its interval excluded zero. In Scenario 2, the differences narrowed to −294 and −13; in Scenario 3, they narrowed to −562 and −244.

**Table 7.** PCR reclassification sensitivity analysis: differences in diagnostic outcomes per 10,000 patients.

| **RMg scenario** | **PCR reclassification assumption** | **PCR specificity (mean)** | **FP difference (95% interval)** | **TP difference (95% interval)** |
|---|---|---|---|---|
| 1. Culture | None (f=0) | 0.650 | −874 (−1,536 to −153) | −36 (−526 to 415) |
| 1. Culture | 8/11 (f=0.727) | 0.870 | +394 (−207 to 1,104) | −202 (−665 to 137) |
| 1. Culture | 85.8% (f=0.858) | 0.927 | +720 (142 to 1,419) | −215 (−677 to 116) |
| 2. Adjudicated | None (f=0) | 0.650 | −1,386 (−1,901 to −852) | +23 (−493 to 526) |
| 2. Adjudicated | 8/11 (f=0.727) | 0.870 | −294 (−685 to 180) | −175 (−642 to 182) |
| 2. Adjudicated | 85.8% (f=0.858) | 0.927 | −13 (−359 to 448) | −191 (−658 to 155) |
| 3. Embedded service | None (f=0) | 0.650 | −1,799 (−2,330 to −1,276) | +157 (−262 to 573) |
| 3. Embedded service | 8/11 (f=0.727) | 0.870 | −562 (−932 to −154) | −14 (−376 to 265) |
| 3. Embedded service | 85.8% (f=0.858) | 0.927 | −244 (−547 to 130) | −28 (−390 to 244) |

Note to Table 7: Values are means (95% simulation intervals) from 10,000 probabilistic iterations, expressed as RMg minus PCR; negative values favour RMg. PCR reclassification fractions are assumptions, not observed PCR confirmation rates. The 85.8% value denotes the share of apparent false-positive detections associated with prior targeted antibiotics, not the share confirmed as infections. Scenario-specific target prevalence is held fixed. All true-positive difference intervals include zero.

## DISCUSSION

This early health economic analysis was undertaken to inform the possible design of future prospective studies, including RCTs, comparing RMg with PCR in severe presentations of respiratory diseases. The model provides a framework for identifying which uncertainties are decision-relevant and where additional evidence may be most valuable in interpreting the comparison between RMg and PCR in this patient population.

### Implications for a future trial

In the main analysis, which uses PCR accuracy measured against culture alone, RMg generated fewer modelled false positives in all three scenarios. This apparent advantage should be interpreted in light of the different adjudication assumptions applied to the RMg and PCR inputs. The PCR reclassification sensitivity analysis substantially narrowed the difference in every scenario and reversed the mean comparison under the culture-only scenario, although several simulation intervals included no difference. These results suggest that comparative false-positive counts are sensitive to how culture-discordant detections are handled, rather than establishing that either technology has intrinsically greater sample-level specificity. A future trial should prespecify a common sample-level reference standard and adjudication protocol for both tests, while recording how discordant detections are investigated and measuring their clinical consequences, including downstream antimicrobial use and resource requirements.

Sensitivity also remains relevant despite similar modelled estimates for RMg and PCR. A future trial could therefore estimate sensitivity with sufficient precision to determine whether RMg lies above or below modelled switching values. This may be important if sensitivity is known or considered to vary by factors such as patient population, organism type, and laboratory workflows.

The model also treats RMg and PCR as alternative strategies applied to a single, undifferentiated pathogen context. In practice, their relative performance differs by organism class (16). A further particular contribution of RMg may lie in the detection of unexpected or novel organisms, and this is likely to be an important consideration in a future trial. Similarly, a future pragmatic clinical trial could record how results are acted upon in real time, and could measure consequences including treatment changes, length of stay, adverse drug events, and mortality.

The analysis is therefore best interpreted as a sensitivity exercise showing how conclusions could change under alternative adjudication assumptions. It does not estimate the effect of applying an actual common adjudication protocol to both tests.

### Limitations

The analysis has several limitations. A core issue is that it applies value-of-information concepts in a non-monetary setting. In the absence of cost data, we did not estimate decision-theoretic value-of-information outcomes. Our analyses focused on diagnostic categories rather than the potential value of RMg in detecting unexpected findings, which was identified as a key benefit of the technology in the mixed-methods study by Thompson et al (25). However, because the occurrence of unexpected findings is an increasingly well-established feature of RMg in this context, the associated uncertainty is limited.

PCR diagnostic accuracy was sourced from Rodríguez-Gómez et al (19), a single-centre ICU evaluation of suspected nosocomial lower respiratory tract infection. Its sample-level estimates are more compatible with the modelled unit of analysis than the organism-level agreement estimates reported by Poole et al, but the Rodríguez-Gómez et al (19) population (including HAP, VAP and ventilator-associated tracheobronchitis) is not identical to the broader population modelled here. It included 344 samples from 236 patients; the published diagnostic analysis treated samples independently, so possible within-patient correlation from repeat samples is not represented in the beta distributions. In addition, both Rodríguez-Gómez et al (19) and the RMg studies used culture-based comparators; a culture-negative/PCR-positive result may not necessarily represent a clinically false-positive result. The uncertainty analyses used single-parameter regressions.

Antimicrobial prescribing outcomes were modelled using different structures for RMg and PCR, reflecting differences in how these outcomes were reported in the source studies.

RMg antimicrobial outcomes were treated as mutually exclusive and exhaustive categories, whereas PCR outcomes were modelled as overlapping binary indicators. This structural asymmetry limits direct comparison of stewardship outcomes.

The three modelled reference-standard scenarios are not directly comparable with one another. Scenarios 1 and 2 used the same RMg source study and population, and differed according to whether confirmatory testing was used. In the main analysis, Scenario 2 applies additional adjudication to RMg-discordant detections without equivalent re-adjudication of PCR results, creating potential differential-verification bias that may favour RMg. In addition, PCR diagnostic accuracy was sourced from a separate ICU cohort; differences in population, prior antibiotic exposure, specimen mix and reference-standard procedures may affect transportability.

## CONCLUSIONS

This early modelling analysis suggests that RMg and PCR testing may deliver broadly similar true-positive yields in hospitalised presentations of severe respiratory infection. In the main analysis, using sample-level PCR accuracy measured against culture alone, RMg generated fewer modelled false positives under each of the three RMg reference-standard scenarios. However, the PCR reclassification sensitivity analysis substantially narrowed this difference. These findings show that comparative false-positive estimates are sensitive to the reference standard and the adjudication assumptions applied to each test; they should not be interpreted as a head-to-head comparison or proof of clinical specificity.

Future trials should prioritise prespecified, symmetric sample-level adjudication of culture-discordant detections in both arms, and measure downstream clinical consequences. The ability of RMg to identify unexpected organisms also warrants evaluation.

## Data Availability

Data and code used in this paper are available from github.com/pdixon-econ/RMg

https://github.com/pdixon-econ

## REFERENCES

1. de Albuquerque Pessoa dos Santos Y, Tomazini BM, dos Santos MHC, de Queiroz EL, Pastore Júnior L, Costa ELV, et al. Impact of syndromic molecular diagnostics on antimicrobial adequacy and time to therapy in critically ill patients with pneumonia: a systematic review and meta-analysis of randomized trials. Critical Care. 2025;29(1):379.

2. Markussen DL, Serigstad S, Ritz C, Knoop ST, Ebbesen MH, Faurholt-Jepsen D. Diagnostic stewardship in community-acquired pneumonia with syndromic molecular testing: a randomized clinical trial. JAMA Netw Open 2024; 7: e240830. 2024.

3. Torres A, Niederman MS, Chastre J, Ewig S, Fernandez-Vandellos P, Hanberger H, et al. International ERS/ESICM/ESCMID/ALAT guidelines for the management of hospital-acquired pneumonia and ventilator-associated pneumonia: guidelines for the management of hospital-acquired pneumonia (HAP)/ventilator-associated pneumonia (VAP) of the European Respiratory Society (ERS), European Society of Intensive Care Medicine (ESICM), European Society of Clinical Microbiology and Infectious Diseases (ESCMID) and Asociación Latinoamericana del Tórax (ALAT). European Respiratory Journal. 2017;50(3).

4. Cillóniz C, Torres A, Niederman MS. Management of pneumonia in critically ill patients. BMJ. 2021;375:e065871.

5. Rytter H, Jamet A, Coureuil M, Charbit A, Ramond E. Which Current and Novel Diagnostic Avenues for Bacterial Respiratory Diseases? Front Microbiol. 2020;11:616971.

6. Penner J, Hassell J, Brown JR, Mankad K, Storey N, Atkinson L, et al. Translating metagenomics into clinical practice for complex paediatric neurological presentations. J Infect. 2023;87(5):451–8.

7. Edgeworth JD. Respiratory metagenomics: route to routine service. Current Opinion in Infectious Diseases. 2023;36(2):115–23.

8. Gu W, Deng X, Lee M, Sucu YD, Arevalo S, Stryke D, et al. Rapid pathogen detection by metagenomic next-generation sequencing of infected body fluids. Nat Med. 2021;27(1):115–24.

9. Charalampous T, Kay GL, Richardson H, Aydin A, Baldan R, Jeanes C, et al. Nanopore metagenomics enables rapid clinical diagnosis of bacterial lower respiratory infection. Nat Biotechnol. 2019;37(7):783–92.

10. Mascarenhas AC, Kantor RS, Thissen J, Kok CR, Borucki M, Morales C, et al. Metagenomic sequencing identifies potential respiratory pathogens in PCR-negative subset of surveillance samples. Scientific Reports. 2026.

11. Batool M, Galloway-Peña J. Clinical metagenomics—challenges and future prospects. Frontiers in Microbiology. 2023;Volume 14 - 2023.

12. Charalampous T, Alcolea-Medina A, Snell LB, Williams TGS, Batra R, Alder C, et al. Evaluating the potential for respiratory metagenomics to improve treatment of secondary infection and detection of nosocomial transmission on expanded COVID-19 intensive care units. Genome Med. 2021;13(1):182.

13. Simner PJ, Miller S, Carroll KC. Understanding the Promises and Hurdles of Metagenomic Next-Generation Sequencing as a Diagnostic Tool for Infectious Diseases. Clin Infect Dis. 2018;66(5):778–88.

14. Govender KN, Street TL, Sanderson ND, Eyre DW. Metagenomic Sequencing as a Pathogen-Agnostic Clinical Diagnostic Tool for Infectious Diseases: a Systematic Review and Meta-analysis of Diagnostic Test Accuracy Studies. J Clin Microbiol. 2021;59(9):e0291620.

15. Charalampous T, Alcolea-Medina A, Snell LB, Alder C, Tan M, Williams TGS, et al. Routine Metagenomics Service for ICU Patients with Respiratory Infection. Am J Respir Crit Care Med. 2024;209(2):164–74.

16. Alcolea-Medina A, Snell LB, Humayun G, Al-Yaakoubi N, Ward D, Alder C, et al. Rapid pan-microbial metagenomics for pathogen detection and personalised therapy in the intensive care unit: a single-centre prospective observational study. The Lancet Microbe. 2025;6(10).

17. Yan M, Shang L, Wang Y, Wang C, Cao B. Metagenomic next-generation sequencing on treatment strategies and prognosis of patients with lower respiratory tract infections: A systematic review and meta-analysis. International Journal of Antimicrobial Agents. 2025;65(3):107440.

18. Green N KE, Thom H, Dixon P. Decision tree models. In: Baio G TH, Pechlivanoglou P, editor. R for Health Technology Assessment: Springer; 2025, in press.

19. Rodríguez-Gómez M, Martínez-Sagasti F, Calle-Romero M, Prieto-Cabrera A, De La Montaña-Díaz P, Díaz-De la Torre I, et al. RAPID-CARE: Rapid Antibiotic Optimization in the ICU After Implementation of a Pneumonia Multiplex PCR Test-A Real-World Evaluation. Antibiotics (Basel). 2025;14(11).

20. Poole S, Tanner AR, Naidu VV, Borca F, Phan H, Saeed K, et al. Molecular point-of-care testing for lower respiratory tract pathogens improves safe antibiotic de-escalation in patients with pneumonia in the ICU: Results of a randomised controlled trial. J Infect. 2022;85(6):625–33.

21. Heath A, Kunst N, Jackson C. Value of information for healthcare decision-making: CRC Press; 2024.

22. Jalal H, Dowd B, Sainfort F, Kuntz KM. Linear regression metamodeling as a tool to summarize and present simulation model results. Med Decis Making. 2013;33(7):880–90.

23. Saltelli A, Ratto M, Andres T, Campolongo F, Cariboni J, Gatelli D, et al. Global sensitivity analysis: the primer: John Wiley & Sons; 2008.

24. Brown LD, Cai TT, DasGupta A. Interval estimation for a binomial proportion. Statistical science. 2001;16(2):101–33.

25. Thompson A, Lenzi L, Snell LB, Wyncoll D, Batra R, Gelinas S, et al. Evaluating Clinical Metagenomics as a Complex Intervention in ICU Settings: A Mixed Methods Study. Available at SSRN 5932757. 2025.

